# Heterogeneity of language development and early intervention services in autistic 2-year-olds

**DOI:** 10.64898/2026.12.22.26371243

**Authors:** Rebecca P. Thomas, Anjali Bose, Susan Faja, Carol L. Wilkinson

## Abstract

Language development varies widely among young autistic children. Standardized scores may underestimate progress in children with substantial delays. This study examined expressive language delay and progress from 2 to 3–4 years of age in 76 autistic toddlers from three longitudinal studies, and whether developmental skills, caregiver education, and intervention services were related to progress. Expressive growth rate was calculated as the change in expressive language age equivalent per month elapsed; children with a growth rate of at least 0.5 were classified as Progressing. At 2 years of age, 51% of children had an expressive language delay, and 79% of these children remained delayed one year later. Although 64% of delayed children were classified as Progressing in their expressive language, most of these children still met criteria for language delay using standardized scores. Fourteen children showed essentially no measurable expressive gain. Among delayed children, higher verbal and nonverbal developmental quotients (DQs) at 2 years of age predicted faster growth, and verbal DQ remained a unique predictor when both were considered together. Higher caregiver education was associated with higher verbal DQ at 2 years of age but did not predict growth after accounting for verbal DQ. Most children (85%) received intervention at 3–4 years of age, but weekly hours varied widely and were not related to language delay status, developmental level, caregiver education, or progress. Measuring growth relative to age may capture meaningful progress missed by delay classifications using standardized measures. Supporting language skills before age 2 may be an important opportunity.

**Lay Summary:** Over one year, most autistic toddlers who started with language delays gained expressive language skills, although their standard test scores remained below age expectations, and a smaller group showed little progress. Gains were most closely linked to children’s language skills at age 2, with less clear links to parents’ education or how much intervention a child received. These findings support offer language services as soon as delay is identified, including while families wait for an autism evaluation.

## Introduction

Delays in language development are a common presenting concern for toddlers diagnosed with autism, with at least half of autistic children under three having co-occurring language delays. Language development after an autism diagnosis does not follow a straight or well-understood path. Language profiles at the time of early diagnosis are highly heterogeneous (e.g., Broome et al., 2023; Hedvall et al., 2014; Weismer & Kover, 2015). Longitudinal studies find that while some children make substantial progress over time, others remain stagnant, or even decline, in their language abilities (Hedvall et al., 2014; Paul et al., 2008). It is estimated that 30% of children remain minimally verbal throughout their life (Kasari et al., 2013). For autistic children initially presenting with delays, the extent of language progress in the subsequent preschool years is a robust predictor of later adaptive functioning, academic achievement, and social outcomes (Billstedt et al., 2005; Howlin et al., 2004).

Language development is particularly variable in autistic children between 2 and 6 years (Broome et al., 2023; Pickles et al., 2014), suggesting that this developmental period may be more sensitive to intervention and language environment. Child factors, such as nonverbal cognitive ability, joint attention, early communicative gestures, and baseline language skills are associated with later language outcomes (Anderson et al., 2007; Luyster et al., 2008; Thurm et al., 2007). For example, toddlers with more significant early language delays are more likely to have slower progress (Anderson et al., 2007; Ellis Weismer & Kover, 2015). Yet language change varies substantially even among children with similar baseline profiles, highlighting the need for longitudinal study beginning near diagnosis.

Environmental factors may also shape early language development. In the general population, caregiver education is one of the most consistent correlates of child language: higher caregiver education and socioeconomic status (SES) are associated with richer language input and better developmental outcomes (Hoff, 2003, 2006; Rowe, 2008). Caregiver education is also a practical, widely available indicator of family context, well suited to multi-study research. In autism, however, findings are mixed, with some studies reporting positive associations with caregiver education or income and others finding none (Olson et al., 2021; Pecukonis et al., 2022, 2024), possibly because some samples skewed toward middle-to-high income and college-educated families. These mixed findings could be due to income and education samples in some of these studies skewing towards mid-high income and college education levels. Access to early intervention further complicates interpretation, as children with greater delays may receive more intensive services, and access may itself vary by SES. Few longitudinal studies have examined child-level predictors, demographic factors, and service receipt together beginning at age 2.

Although several longitudinal studies have examined language outcomes in preschool and school-age children with autism (Charman et al., 2005; Pickles et al., 2014; Szatmari et al., 2015; Thurm et al., 2007), fewer have characterized language trajectories beginning at 2 years of age and focusing specifically on change across the third year of life. Many prior studies include broader baseline age ranges, emphasize longer-term outcomes, or do not concurrently examine demographic and intervention-related factors during this period of rapid developmental change.

The current study leverages longitudinal data collected across three studies in 76 autistic toddlers assessed at age 2 and followed one year later. We aimed to (1) characterize the distribution and heterogeneity of expressive and receptive language abilities at age 2 and quantify variability in language outcomes at age three, (2) examine child-level (baseline verbal and nonverbal abilities) and family (caregiver education) factors associated with persistent language delay and magnitude of language change, and (3) describe patterns of intervention service receipt between ages two and three, and evaluate whether service intensity differed according to language profile or demographic characteristics.

## Methods

### Participants

This secondary analysis used data from three longitudinal studies of development in autistic children: the Individual Development of Executive Attention (IDEA) Study, the Infant Sibling Project (ISP), and the Brain Indicators of Developmental Growth (BRIDGE) Study. The harmonized dataset included 76 autistic participants enrolled between 23-35 months of age (T1) and seen again for follow-up one year later (36-47 months of age; T2; Table 1). Exclusion criteria were prematurity (< 34 weeks’ gestational age), birth trauma, unstable seizure disorder, current use of anticonvulsant medications, monogenetic disorders, and uncorrected hearing/vision problems. Only primary English-speaking families (ISP, BRIDGE: 75% or more, IDEA: 50% or more) were included.

**Table 1.** Sample Demographics.

| Demographic category | Total sample<br>n (%) | Delayed at 2 years<br>n (%) | Not delayed at 2 years<br>n (%) | *p* |
|---|---|---|---|---|
| Total sample | 76 (100) | 39 (100) | 37 (100) |  |
| Age in months |  |  |  |  |
| Age at 2 years (months) | 28.11 (4.16) | 28.16 (3.78) | 28.05 (4.59) | .905 |
| Age at 3-4 (months) | 40.75 (4.58) | 40.86 (4.24) | 40.63 (4.97) | .832 |
| Sex |  |  |  | .439 |
| Male | 56 (73.7) | 27 (69.2) | 29 (78.4) |  |
| Female | 20 (26.3) | 12 (30.8) | 8 (21.6) |  |
| Race |  |  |  | .372 |
| White | 50 (65.8) | 22 (56.4) | 28 (75.7) |  |
| Black | 7 (9.2) | 4 (10.3) | 3 (8.1) |  |
| Asian | 6 (7.9) | 4 (10.3) | 2 (5.4) |  |
| Other | 4 (5.3) | 2 (5.1) | 2 (5.4) |  |
| More than One Race | 9 (11.8) | 7 (17.9) | 2 (5.4) |  |
| Ethnicity |  |  |  | .193 |
| Non-Hispanic | 65 (85.5) | 31 (79.5) | 34 (91.9) |  |
| Hispanic | 11 (14.5) | 8 (20.5) | 3 (8.1) |  |
| Highest Caregiver Education |  |  |  | .085 |
| High school graduate or GED | 9 (11.8) | 7 (17.9) | 2 (5.4) |  |
| Some college | 5 (6.6) | 2 (5.1) | 3 (8.1) |  |
| Two year degree or trade/vocational school | 5 (6.6) | 3 (7.7) | 2 (5.4) |  |
| Four-year degree (e.g., B.A.) | 21 (27.6) | 14 (35.9) | 7 (18.9) |  |
| Graduate/professional degree (e.g., M.A., M.B.A., M.D., Ph.D.) | 29 (38.2) | 10 (25.6) | 19 (51.4) |  |
| Not disclosed/unknown | 7 (9.2) | 3 (7.7) | 4 (10.8) |  |
| Annual Income* |  |  |  | .819 |
| \$20,000-\$40,000 | 7 (9.2) | 5 (12.8) | 2 (5.4) |  |
| \$40,000-\$70,000 | 5 (6.6) | 3 (7.7) | 2 (5.4) |  |
| \$70,000 and greater | 49 (64.5) | 26 (66.7) | 23 (62.2) |  |
| Less than \$20,000 | 4 (5.3) | 2 (5.1) | 2 (5.4) |  |
| Not disclosed/unknown | 11 (14.5) | 3 (7.7) | 8 (21.6) |  |

Note. Values are n (%) unless noted; ages are M (SD). For analyses, some college and two-year/trade degree were combined. \*Annual income was harmonized across studies so that income values were grouped within a \$5,000 range to fit into categories.

### Behavioral Assessments

All studies in the dataset used the Mullen Scales of Early Learning (MSEL; Mullen, 1995) to assess nonverbal skills. It contains four subscales (Visual Reception (VR), Fine Motor (FM), Expressive Language (EL), Receptive Language (RL)) which provide T scores and age equivalents. Developmental quotients (DQs) were calculated for each child by dividing age equivalents on relevant domains (Nonverbal: VR, FM, Verbal: EL, RL) by the child’s chronological age and multiplying by 100 (Bishop et al., 2015).

IDEA and ISP also used the MSEL to assess receptive and expressive language skills. BRIDGE used the Preschool Language Scales, 5^th^ Edition (PLS-5; Zimmerman et al., 2011). The PLS-5 has been used in many pediatric samples with varying language abilities (Riley et al., 2019). The Expressive Communication and Auditory Comprehension scales were used to measure expressive and receptive language, respectively. To harmonize across studies, verbal DQs were calculated using receptive and expressive language age-equivalents.

### Categorization of Language Development Profiles

Language profiles were categorized both by language delay status (Language Delayed, Not Delayed) at each time point, and by progression of language development between time points (Progressing, Not Progressing). Language delay was defined as having standard scores at or below the 10^th^ percentile on expressive language measures (PLS Expressive Communication standard score ≤ 80); MSEL Expressive Language T score ≤ 37).

Progressing and Not Progressing profiles were determined using a language growth rate, defined as (expressive language age equivalent [AE] at T2 − expressive language AE at T1) divided by (age at T2 − age at T1). Participants with less than 6 months of gain over a 1-year period (growth rate < 0.5) were categorized as Not Progressing. The Not Progressing group also included any participant with a verbal DQ < 50 at 3–4 years of age; this criterion did not change any child’s classification.

### Intervention History

Parents completed intervention histories at each study visit. Because the three studies used different questionnaires that varied in the services asked about, the time frame for reporting, and whether hours per week and setting were recorded, study-specific items and parents’ free-text responses were mapped onto eight common types of service (Table 2). Hours per week were summed across all types of service to create a Total Intervention Hours/Week variable, which included time in special education programs (largely preschool classroom time). Because classroom hours are not comparable to individual therapy hours, we also calculated Therapy Hours/Week (speech therapy, occupational therapy, physical therapy, and applied behavior analysis [ABA], regardless of setting).

**Table 2.**
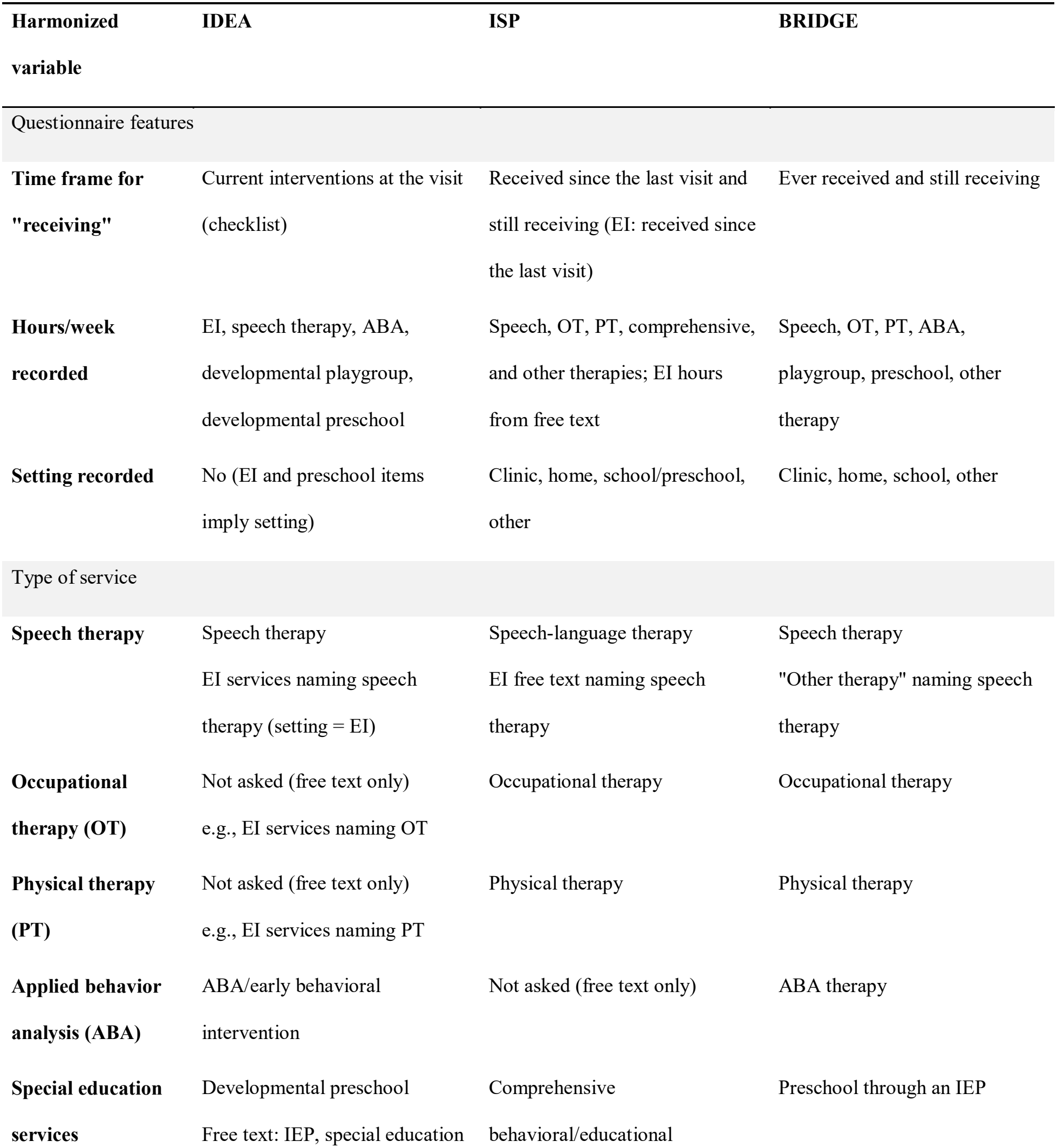
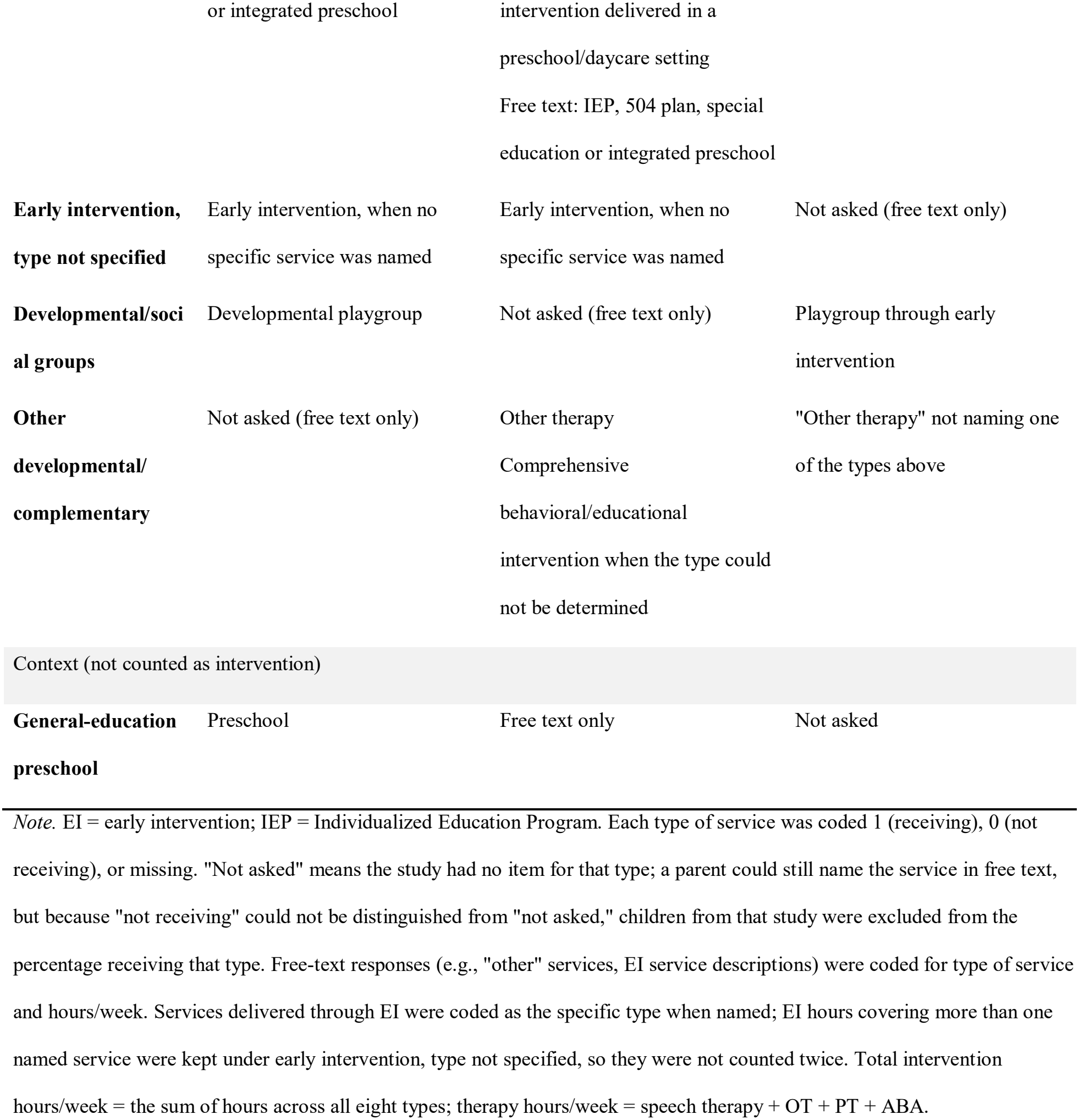
Harmonization of Intervention Data Across Studies, by Type of Service.

### Statistical Analysis

Analyses were conducted in Python [3.7] using pandas (McKinney, 2010), SciPy (Virtanen et al., 2020) and statsmodels (Seabold & Perktold, 2010). All tests were two-tailed with α = .05, and estimates are reported with 95% confidence intervals. Each analysis included all children with complete data; sample sizes are reported for each analysis. Descriptive statistics and Pearson correlations summarized language and developmental skills at 2 years of age.

#### Stability of Language Delay and Language Growth

We described changes in delay status between 2 and 3–4 years of age and tested change in the proportion delayed with an exact McNemar test. Among children delayed at 2 years of age, we described the distribution of expressive growth rate and the proportion classified as Progressing with a Wilson 95% confidence interval.

#### Verbal and Nonverbal Abilities

The association between verbal and nonverbal DQ at 2 years of age was tested with a Pearson correlation in the full sample and within each delay group. Hierarchical linear regression then tested whether language delay status moderated this association: nonverbal DQ (mean-centered) was entered first, followed by language delay status and then the nonverbal DQ × delay status interaction. Each step was evaluated with the change in *R*² and an *F*-change test, and simple slopes of nonverbal DQ were estimated for each delay group.

#### Cognitive Predictors of Language Growth

Among children delayed at 2 years of age, separate linear regressions tested whether verbal DQ and nonverbal DQ at 2 years of age predicted expressive growth rate from 2 to 3–4 years of age. Standardized coefficients (β) were reported to allow comparison across predictors. An exploratory model included both predictors to assess their unique contributions, and multicollinearity was checked with variance inflation factors.

#### Caregiver Education

Caregiver education was defined as the highest education of any caregiver and treated as a four-level ordinal variable. Associations between caregiver education and developmental quotients at 2 years of age were tested with linear regression in the full sample, separately for verbal and nonverbal DQ. An additional verbal DQ model controlled for nonverbal DQ to test whether associations were specific to language. Among children delayed at 2 years of age, growth rate was regressed on caregiver education, with and without adjustment for verbal DQ at 2 years of age. Because group sizes and variability differed across education levels, these models used heteroskedasticity-robust (HC3) standard errors.

#### Predictors of Expressive Language Growth

Logistic regressions tested whether verbal DQ, nonverbal DQ, and caregiver education predicted Progressing status among children delayed at 2 years of age. Because of the limited number of children in the Not Progressing group, each predictor was tested in a separate model. An exploratory model included both verbal and nonverbal DQ. Odds ratios were reported per 10-point difference in DQ and per 1-level difference in caregiver education.

#### Intervention Services

Descriptive statistics characterized the types and intensity of intervention services received at 3–4 years of age by language delay status at 2 years of age. For each type of service, percentages were calculated among children whose study asked about that service, with Wilson 95% confidence intervals, and receipt was compared between delay groups with Fisher’s exact tests. Because studies used different reporting windows for early intervention (EI), EI was described separately by study. Weekly hours were compared between delay groups with Mann–Whitney tests. Linear regressions with HC3 standard errors tested whether total weekly intervention hours at 3–4 years of age were associated with verbal DQ, nonverbal DQ, or language delay status at 2 years of age, and whether caregiver education was associated with intervention hours, alone and after accounting for verbal DQ. The same models were run for therapy hours, speech therapy hours, and ABA hours.

Intervention analyses were repeated excluding ISP participants because of differences in the reporting window (Supporting Information S1). Among children delayed at 2 years of age, intervention exposure was also examined in relation to language progress (Supporting Information S2).

## Results

### Language Ability at 2 years of Age

At 2 years of age (*M* age = 28.1 months, *SD* = 4.2), language ability varied widely across the sample of autistic toddlers (Figure 1). Receptive language age equivalents ranged from 1 to 41 months (*M* = 20.4, *SD* = 9.7; *Mdn* = 23, IQR = 13–27). Expressive language age equivalents ranged from 5 to 42 months (*M* = 20.8, *SD* = 8.7; *Mdn* = 20, IQR = 15–27). Receptive and expressive skills were strongly correlated, *r*(74) = .85, *p* < .001. At the individual-child level, 42% had higher receptive than expressive skills, and 51% showed the reverse. The gap between receptive and expressive skills was wide and ranged from 14 months in one direction to 10 months in the other.

**Figure 1.**
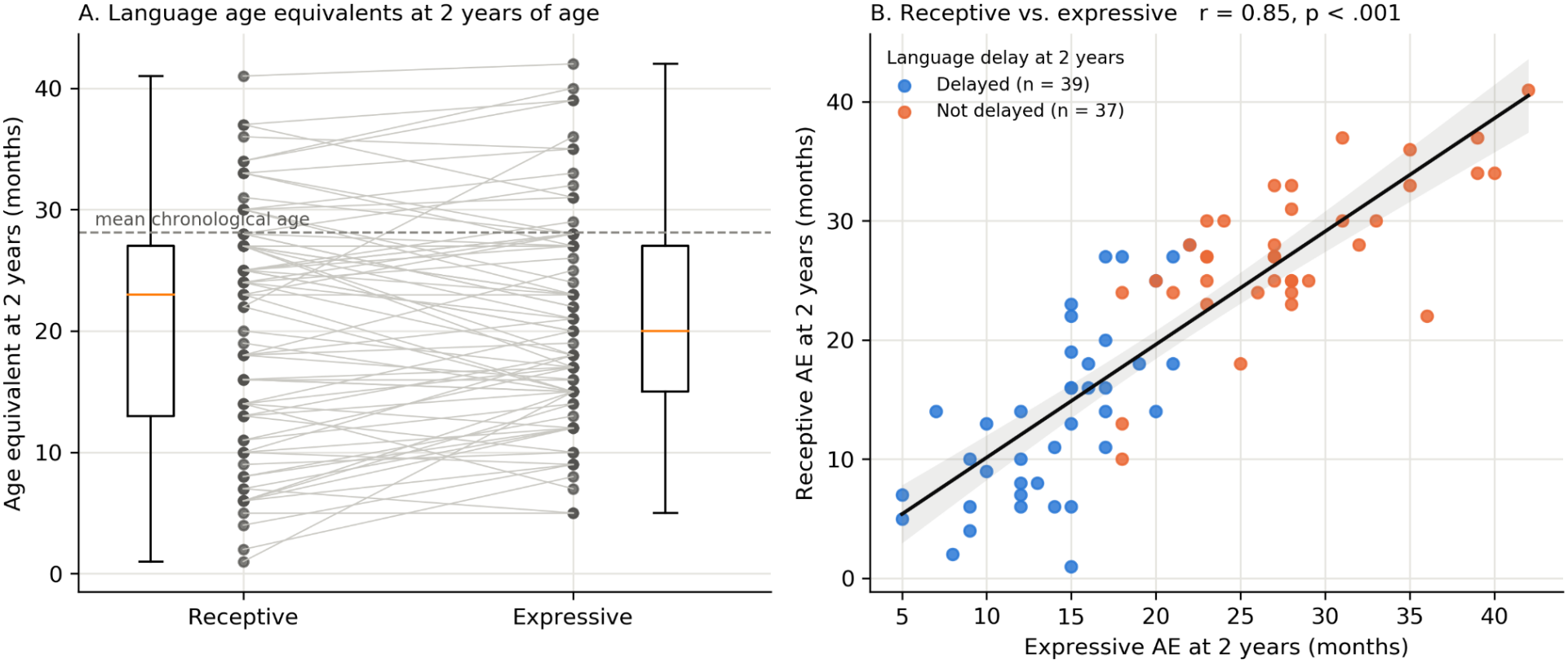
(A) Receptive and expressive AEs at 2 years of age, with each child’s two scores connected by a gray line (dashed line is the mean chronological age of the sample). (B) Receptive vs. expressive AE, with color indicating delay status at 2 years of age, and the regression line and 95% confidence band for the full sample.

Verbal and nonverbal DQs were similarly spread out (verbal DQ: *M* = 73.9, *SD* = 31.4, range = 17.9–154.2; nonverbal DQ: *M* = 82.6, *SD* = 18.3, range = 48.2–133.3). Thirty-nine children (51.3%) met criteria for expressive language delay. Delayed and non-delayed children were the same age (28.2 vs. 28.1 months). The degree of delay was substantial in the expressive language delay group. Delayed children’s expressive and receptive age equivalents (14.1 and 13.7 months) and verbal DQs (*M* = 49.7) were about half those of their non-delayed peers (27.9 and 27.5 months; *M* = 99.5). On average, delayed children showed expressive language skills that were 14 months below their chronological age, with verbal skills at about half the level expected for their age. Nonverbal DQs were also lower in the delayed group (72.8 vs. 92.8).

### Stability of Language Delay Status

Language delay remained relatively stable in autistic toddlers (Figure 2A). Thirty-nine children (51%) were language delayed at 2 years of age. Of these children, 79% (*n* = 31) remained language delayed at 3–4 years of age. Some children moved between language delay groups from 2 to 3–4 years of age. Eight children who were language delayed at 2 years of age were no longer delayed at 3–4 years of age; three children who were not language delayed at 2 years of age became language delayed at 3–4 years of age. Overall, 86% of children had the same delay status at both ages, and the proportion delayed did not change significantly (exact McNemar test, *p* = .227).

**Figure 2.**
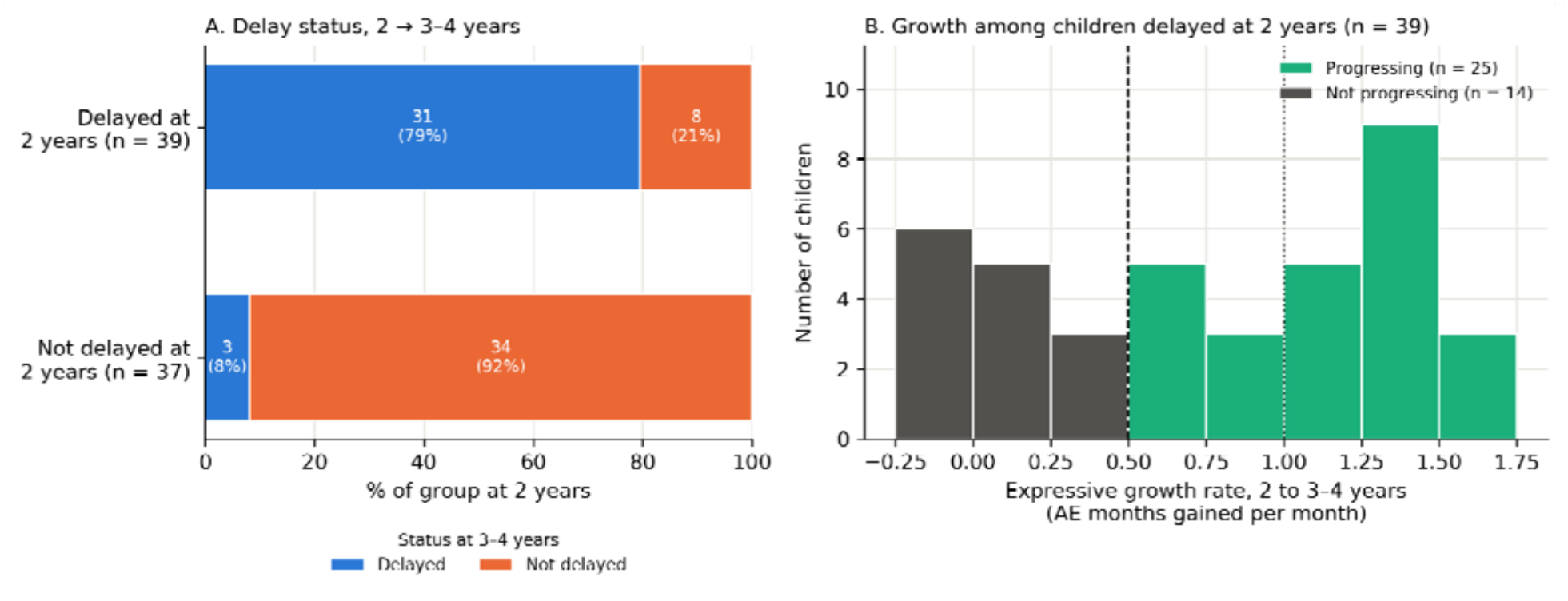
(A) 3-4 year old delay status within each group. (B) Growth rate among children who were language delayed at 2 years of age. The dashed line is the Progressing cutoff (0.5) and the dotted line is expected growth (1 month of gain in expressive language age equivalent per 1 month of chronological age).

### Amount of Developmental Progress Over One Year

Among children delayed at 2 years of age, the mean growth rate from 2 to 3–4 years of age was 0.74 (*SD* = 0.61; range = −0.25 to 1.75), or about 9 months of expressive gain over a 12-month period (Figure 2B). Children who were not language delayed at 2 years of age grew at about the expected pace (*M* = 1.02, *SD* = 0.57), meaning their language growth paralleled their change in chronological age (a 12-month change in age equivalent over a 12-month period corresponds to a growth rate of approximately 1.0).

Twenty-five of the 39 delayed children (64%, 95% CI [48%, 77%]) were classified as Progressing (growth rate ≥ 0.5). Progressing children grew slightly faster than the expected pace (*M* = 1.13, *SD* = 0.35). Not Progressing children showed essentially no measurable gain in expressive language skills (*M* = 0.04, *SD* = 0.20), meaning they showed less than a 1-month change in age equivalent over a 12-month period. Most Progressing children (17 of 25; 68%) still met criteria for language delay at 3–4 years of age. All 8 children whose delay was resolved were in the Progressing group, and all 14 Not Progressing children remained delayed. Many children made meaningful gains that standardized delay classifications did not capture.

### Cognitive Predictors of Language Delay Status and Subsequent Language Growth

Verbal and nonverbal DQs at 2 years of age were strongly correlated, *r* = .76, *p* < .001 (Figure 3). In a hierarchical regression, nonverbal DQ explained 57% of the variance in verbal DQ, *R*² = .57, *F*(1, 74) = 99.68, *p* < .001. Each 1-point increase in nonverbal DQ was associated with a 1.3-point increase in verbal DQ (*b* = 1.30, 95% CI [1.04, 1.56]). Adding delay status explained a further 21% of variance, Δ*R*² = .21, *F*(1, 73) = 69.96, *p* < .001. This is expected, because delay status is defined from expressive scores that also contribute to verbal DQ. The nonverbal DQ × delay status interaction added no explanatory power, Δ*R*² < .001, *F*(1, 72) = 0.15, *p* = .696 (*b* = −0.09, 95% CI [−0.54, 0.36]). The slope relating nonverbal to verbal DQ was nearly identical in children without delay (*b* = 0.83, 95% CI [0.51, 1.16]) and children with delay (*b* = 0.74, 95% CI [0.43, 1.05]), and within-group correlations were similar (*r* = .65 and *r* = .62). Verbal and nonverbal abilities were therefore linked to the same degree whether or not a child had a language delay.

**Figure 3.**
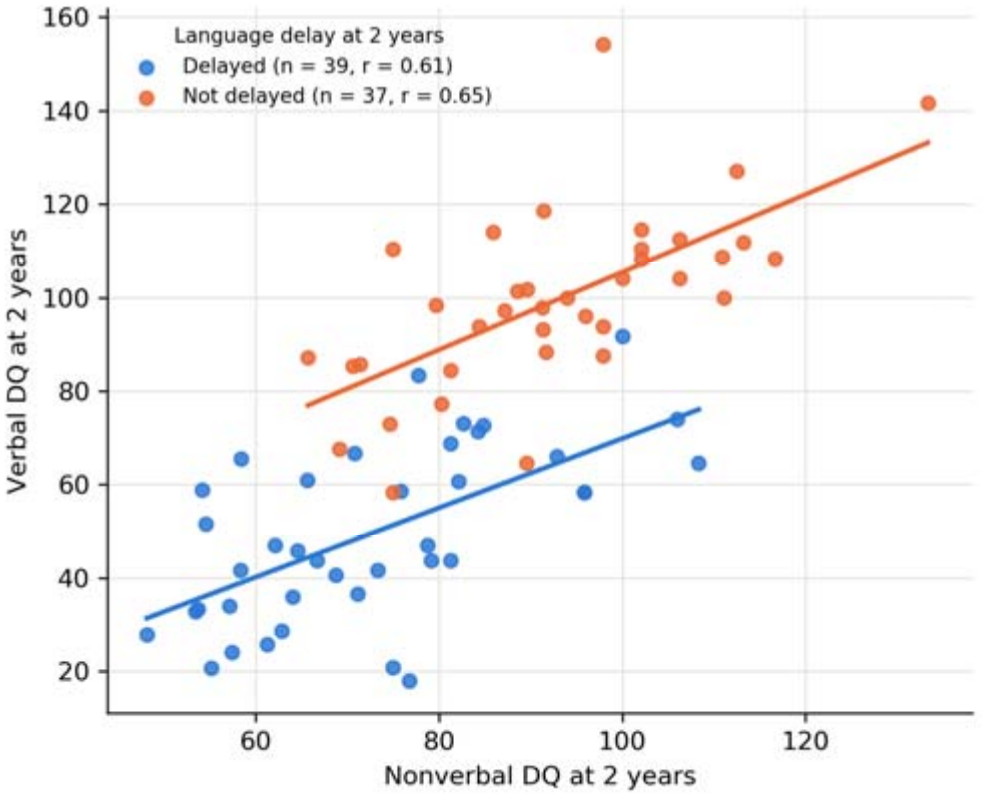
Association between VDQ and NVDQ by delay status at 2 years of age. Each point represents one child categorized by language delay status (delayed: blue, n = 39; not delayed: orange, n = 37). Lines represent linear relationships between nonverbal and verbal developmental quotients (DQs) for each group. Regression slopes did not significantly differ by language delay status.

Among children who were language delayed at 2 years of age, higher verbal DQ was associated with faster expressive language growth between 2 and 3–4 years of age (*b* = 0.020, 95% CI [0.011, 0.028], β = .60, *p* < .001, *R*² = .36; Figure 4). Specifically, a 10-point difference in verbal DQ corresponded to approximately 2.4 additional months of expressive language development over a 12-month period. Higher nonverbal DQ also predicted faster expressive language growth (*b* = 0.020, 95% CI [0.009, 0.032], β = .52, *p* = .001, *R*² = .27). However, when both predictors were included in the same model, verbal DQ remained significantly associated with expressive language growth (*b* = 0.015, β = .46, *p* = .008), whereas nonverbal DQ did not (*b* = 0.009, β = .24, *p* = .155; VIF = 1.61). These findings suggest that verbal DQ accounted for unique variance in subsequent expressive language growth beyond what was explained by nonverbal DQ.

**Figure 4.**
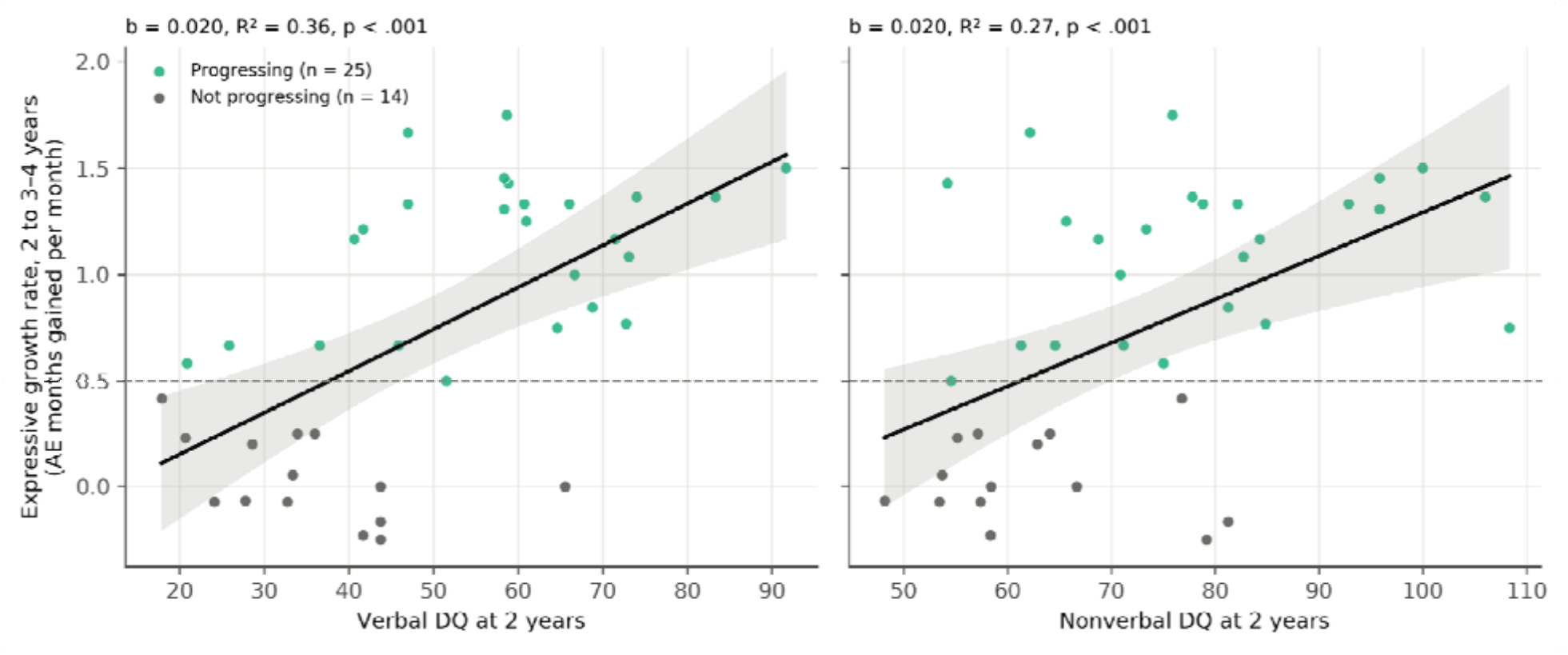
Expressive language growth rate from two to 3–4 years of age compared to verbal (left) and nonverbal (right) developmental quotients at 2 years of age, among children delayed at 2 years of age (n = 39). Lines show the regression fit with 95% confidence bands; the dashed line marks the Progressing cutoff (0.5).

### Caregiver Education and Initial Language Profile

Among the 69 children with caregiver education data, higher education was associated with higher verbal DQ at 2 years of age: Each step up the four-level ordinal scale of education corresponded to about 14 DQ points (*b* = 13.65, 95% CI [7.38, 19.91], β = .45, *p* < .001, *R*² = .20; Figure 5). Education was also associated with nonverbal DQ, although this association was smaller (*b* = 4.77, 95% CI [0.88, 8.65], β = .27, *p* = .016). Education remained associated with verbal DQ after controlling for nonverbal DQ (*b* = 7.99, 95% CI [3.34, 12.65], β = .26, *p* = .001), indicating that the association with verbal ability was not solely explained by overall developmental level. Results were similar using a rank-based (Spearman) correlation, *ρ* = .47, *p* < .001.

**Figure 5.**
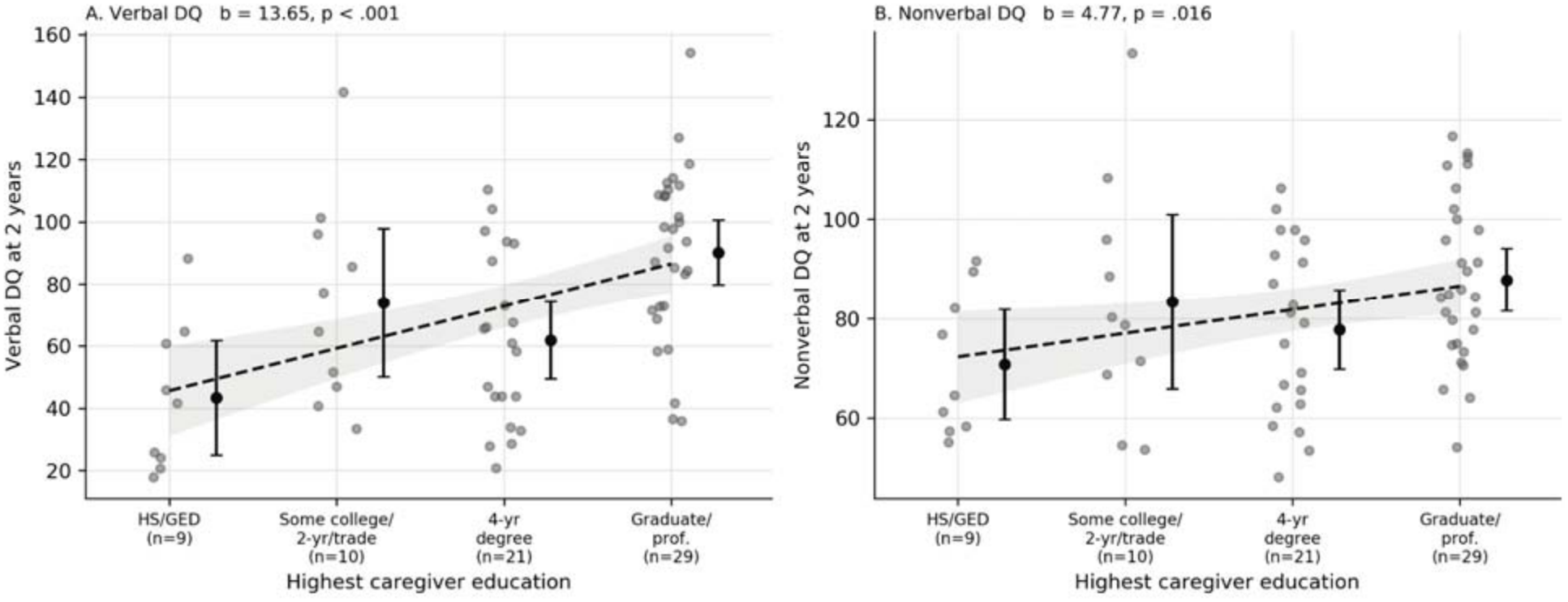
Verbal (A) and nonverbal (B) developmental quotients at 2 years of age by highest caregiver education. Points represent individual children; black markers show group means with 95% confidence intervals. The dashed line shows the linear trend across education levels with a 95% confidence band.

### Caregiver Education and Subsequent Language Growth

Among the 36 delayed 2-year-olds with education data, higher caregiver education was modestly associated with faster expressive growth (*b* = 0.171 per level, 95% CI [0.013, 0.330], β = .31, *p* = .034, *R*² = .10; Figure 6). However, this association did not hold once verbal DQ at 2 years of age was considered (education: *b* = 0.017, 95% CI [−0.150, 0.185], *p* = .840; verbal DQ: *b* = 0.018, *p* < .001). Children from more highly educated families tended to start with stronger verbal skills, and that starting level, rather than education itself, accounted for their faster growth.

**Figure 6.**
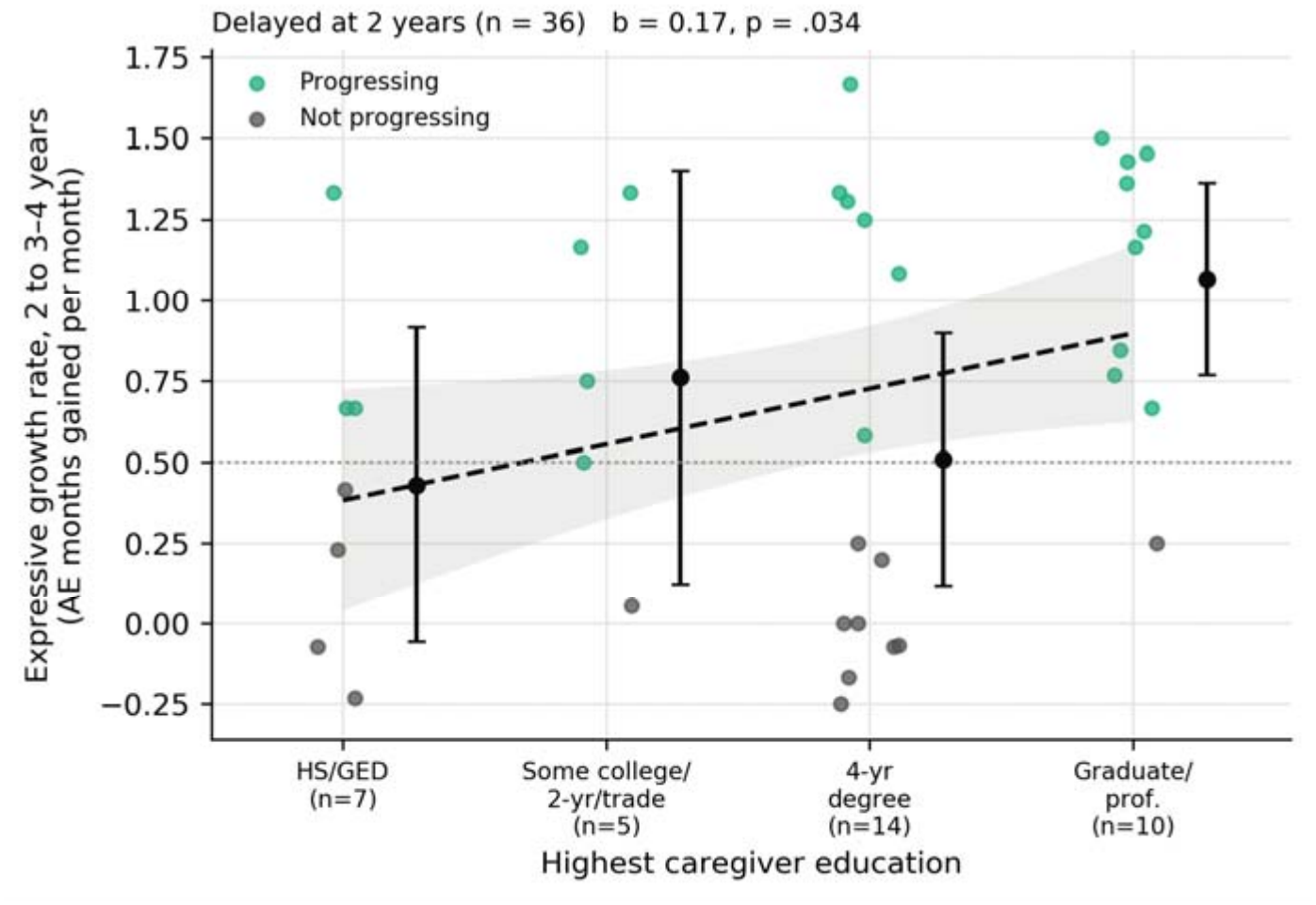
Expressive growth rate from two to 3–4 years of age by highest caregiver education among children delayed at 2 years of age (n = 36). The dashed line shows the unadjusted linear trend with its 95% confidence band; the dotted line marks the Progressing cutoff (0.5).

### Predictors of Expressive Language Growth

Among children delayed at 2 years of age, those classified as Progressing had higher verbal DQs (*M* = 57.8, *SD* = 16.9) and nonverbal DQs (*M* = 78.7, *SD* = 15.0) at 2 years of age than those Not Progressing (verbal: *M* = 35.2, *SD* = 12.2; nonverbal: *M* = 62.3, *SD* = 10.2; Figure 7A–B). The two groups were the same age (28.2 vs. 28.1 months). In separate logistic regressions, each 10-point increase in verbal DQ was associated with 2.6 times higher odds of Progressing (OR = 2.64, 95% CI [1.42, 4.92], *p* = .002), and each 10-point increase in nonverbal DQ with 2.9 times higher odds (OR = 2.86, 95% CI [1.38, 5.96], *p* = .005). In an exploratory model including both predictors, verbal DQ remained significantly associated with Progressing status after accounting for nonverbal DQ (OR = 2.13 per 10 points, 95% CI [1.11, 4.07], *p* = .023), whereas nonverbal DQ was not statistically significant (OR = 2.13, 95% CI [0.87, 5.20], *p* = .096). This model should be interpreted cautiously given the small number of children in the Not Progressing group (*n* = 14). Caregiver education did not significantly predict Progressing status (OR = 1.60 per level, 95% CI [0.84, 3.08], *p* = .156; Figure 7C).

**Figure 7.**
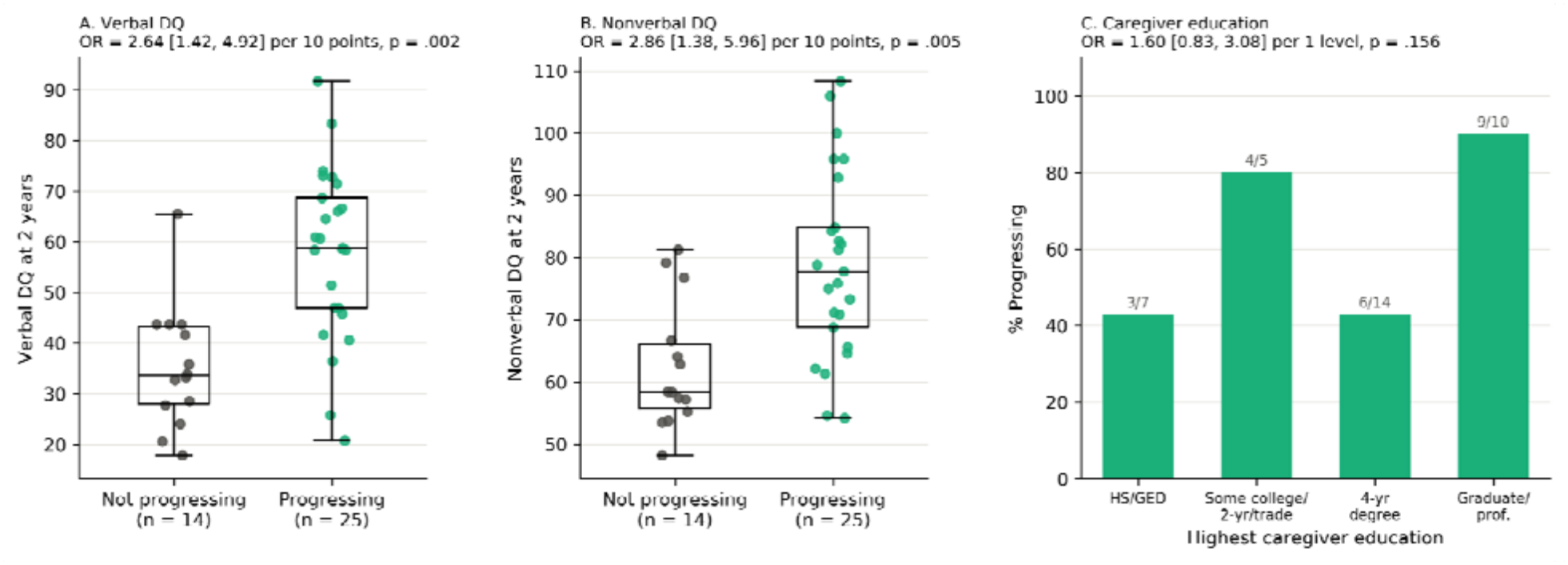
Age 2 characteristics of children with language delay, by whether they made meaningful expressive language progress (growth rate ≥ 0.5) by age 3–4. (A) Verbal and (B) nonverbal developmental quotients; boxes show the median and interquartile range, whiskers extend to 1.5 IQR. (C) Percentage of children Progressing at each level of highest caregiver education.

### Patterns of Intervention Service Receipt

At 3–4 years of age, 85% of children with intervention data (57 of 67) received at least one intervention service, with no difference by delay status at 2 years of age (Figure 8). Speech therapy (59%; 38 of 64) and ABA (61%; 30 of 49) were the most common services, followed by special education services (29%; 14 of 49) and developmental or social groups (14%; 7 of 49). Receipt of each type of service did not differ by delay status at 2 years of age (all Fisher’s exact *p*s ≥ .135). Median weekly hours were about 1 hour for speech therapy, 11 hours for ABA, and 23 hours for special education services, which typically reflected time in a preschool classroom.

**Figure 8.**
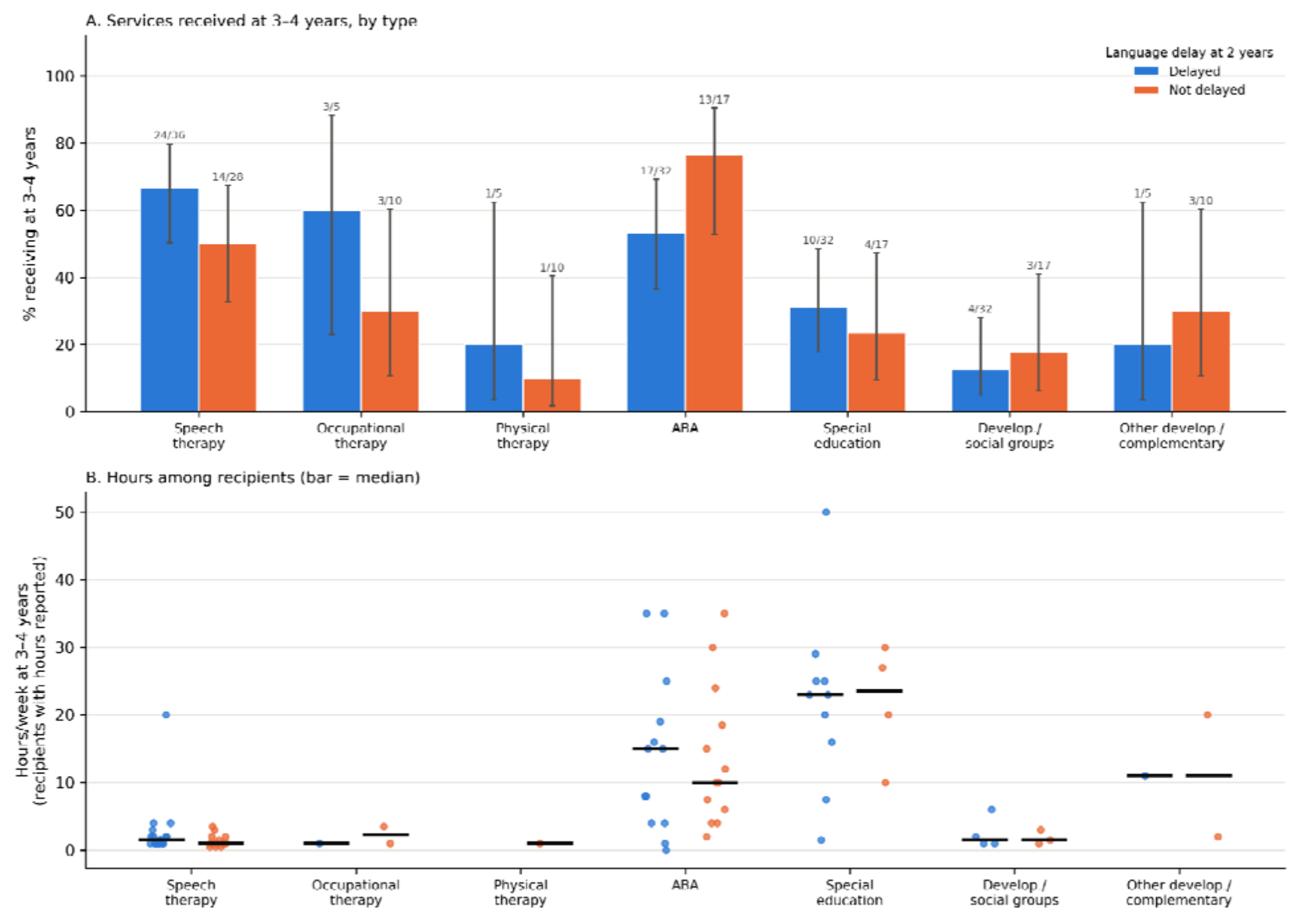
Intervention services at 3–4 years of age by language delay status at 2 years of age. (A) Percentage of children receiving each service, with n receiving/n with data above each bar and Wilson 95% CIs. Percentages include only studies that asked about that service (see Table 2); early intervention is reported by study in the text. (B) Weekly hours among recipients with hours reported; points are individual children and bars show medians.

Intervention intensity varied widely. Among the 62 children with data on intervention hours at 3–4 years of age, children who were delayed at 2 years of age received a median of 6.5 hours per week (*M* = 14.88, *SD* = 17.22, range = 0–70.0) and non-delayed children a median of 6.0 hours (*M* = 12.77, *SD* = 14.25, range = 0–42.5); this difference was not statistically significant (*p* = .925). Total intervention hours at 3–4 years of age were not associated with verbal DQ (*b* = −0.10 hours/week per DQ point, 95% CI [−0.24, 0.03], *p* = .123), nonverbal DQ (*b* = −0.07, 95% CI [−0.33, 0.19], *p* = .581), or delay status at 2 years of age (*b* = 2.11 hours/week, 95% CI [−5.88, 10.09], *p* = .605; Figure 9). Results were similar for therapy hours (speech, occupational, and physical therapy and ABA), speech therapy hours, and ABA hours (all *p*s ≥ .10). Caregiver education was not associated with total hours, either alone (*b* = −2.17, 95% CI [−7.47, 3.13], *p* = .422) or after adjusting for verbal DQ (*b* = −1.00, 95% CI [−6.58, 4.58], *p* = .725).

**Figure 9.**
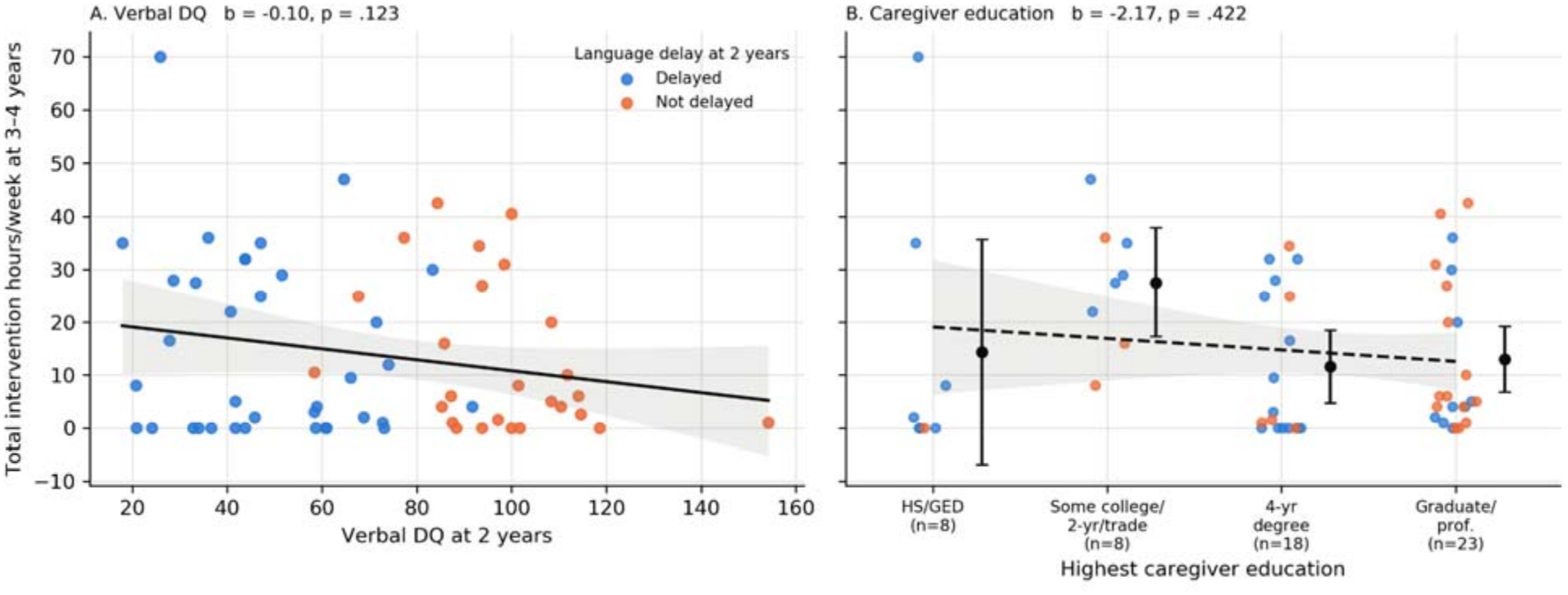
Total weekly intervention hours at 3–4 years of age in relation to (A) verbal developmental quotient at 2 years of age and (B) highest caregiver education, colored by language delay status at 2 years of age. Lines show linear regression fits with 95% confidence bands (unadjusted). In panel B, black markers show group means with 95% confidence intervals.

EI could not be compared directly across studies at 3–4 years of age because the studies used different reporting windows. In IDEA, which asked about current services, 3 of 47 children (6%) were still receiving EI, all of whom had been delayed at 2 years of age. In ISP, which asked about services received since the 24-month visit, 16 of 21 children (76%) had received EI between 2 and 3 years of age (6 of 6 delayed; 10 of 15 not delayed). Results were unchanged when intervention analyses were repeated excluding ISP participants, whose questionnaire used a different reporting window (*n* = 49 with intervention data; Supporting Information S1).

Among children delayed at 2 years of age, intervention hours at 2 and 3–4 years of age were not associated with Progressing status or growth rate. However, Not Progressing children were more likely than Progressing children to be receiving any intervention at 2 years of age (100% vs. 71%, *p* = .033) and ABA at 3–4 years of age (77% vs. 37%, *p* = .036; Supporting Information S2).

## Discussion

Language development among autistic toddlers was marked by two patterns that standard approaches to assessment can obscure. First, many children who remained language delayed made meaningful progress: nearly two-thirds of children delayed at 2 years of age gained expressive language at roughly the pace expected for their age, yet most still met criteria for language delay one year later. Second, a substantial minority made very limited progress, showing essentially no measurable expressive gain over the same period. The factor most closely related to progress was a child’s language ability at 2 years of age, not caregiver education.

Language profiles varied widely among young autistic toddlers. Receptive and expressive skills were strongly correlated at the group level, but individual children differed by up to 14 months between domains. The current study suggests relative, although not universal, stability in expressive language delay status among autistic toddlers; most participants remained in their language delay group between 2 and 3-4 years of age. This finding aligns with prior research highlighting that early expressive language delays are a common and persistent feature among young autistic children (Pickles et al., 2014). Despite this pattern of overall stability, some children moved between delay groups, highlighting the importance of longitudinal assessments in characterizing language profiles in this population.

However, stable delay status did not mean that children were not making progress. The current study used a language growth rate to examine progress in a manner that accounted for the amount of change in chronological time. On average, Progressing children gained about one month in their expressive language “age” for every chronological month that elapsed. This suggests that while these children started at a lower baseline of language skills, their growth was commensurate with age-appropriate development. Despite this growth, most of them remained at a clinical level of language impairment based on standardized assessments. In contrast, the 14 Not Progressing children showed essentially no measurable expressive gain over a 12-month period. These two groups would look similar if only delay status at 3–4 years of age were considered, yet their developmental trajectories, and likely their needs, were quite different.

At 2 years of age, the positive association between nonverbal and verbal DQ was observed in both groups and did not significantly differ as a function of language delay status. Among delayed children, both verbal and nonverbal DQ predicted growth, but only verbal DQ remained a unique predictor of both continuous growth and Progressing status when both were considered together. This suggests that early developmental capacities, and early language skills in particular, may play a critical role in shaping early language trajectories in young autistic children. This finding aligns with the broad literature suggesting the prominent role that language and early cognition play in scaffolding later language development (Ellis Weismer & Kover, 2015; Thurm et al., 2007).

Caregiver education related to where children started, but not to how much they grew. Higher caregiver education levels were associated with stronger verbal abilities at 2 years, even after accounting for nonverbal DQ, and were more weakly associated with nonverbal abilities. Among children who were delayed at 2 years of age, higher caregiver education was associated with faster expressive growth, but not independently of verbal DQ; starting verbal skill, rather than education itself, accounted for later growth. Many children begin receiving services only after an autism diagnosis, which often occurs after age 2 (Maenner et al., 2023; Shaw et al., 2025). Even among children with significant language delays, who tend to be diagnosed earlier, diagnosis typically occurs around 3 years of age (Brett et al., 2016; Mandell et al., 2005), which is after the age at which language skills in the current study predicted later progress. Our findings suggest that supporting language development before that point may be an important opportunity.

Overall, intervention services were highly variable both in the types and intensities of interventions. By 3–4 years of age, most children (85%) were receiving at least one intervention service, most often speech therapy and ABA. Weekly hours ranged from none to 70 hours. However, the amount of intervention received did not appear to follow children’s early developmental profiles. Weekly hours, including therapy, speech, and ABA hours, did not differ by language delay status and were not associated with verbal or nonverbal DQ at 2 years of age.

This suggests that the intensity of services children received after an autism diagnosis may have been shaped less by their early language and developmental profile than by other factors, such as service availability, eligibility criteria, the type of program a family accessed, or family preference. Service intensity may also have reflected aspects of children’s needs that were not captured in the current study, such as behavioral challenges, autism symptom severity, or adaptive functioning. These findings should also be considered in the context of Massachusetts, where state law requires many private insurers to cover autism diagnosis and treatment, including ABA and speech-language therapy (An Act Relative to Insurance Coverage for Autism, 2010), and where Medicaid (MassHealth) has covered ABA for children since 2015. Patterns of service use may differ in states with more limited coverage.

Among children who were delayed at 2 years of age, the amount of intervention received was not associated with language progress. However, children who did not make meaningful progress were more likely to be receiving any intervention at 2 years of age and ABA at 3–4 years of age (Supporting Information S2). This may reflect that children with the greatest developmental needs, who had the lowest verbal and nonverbal DQs at 2 years of age, were more likely to be referred for and receive services. Taken together with the finding that the number of hours children received did not differ by language delay status or developmental level, this pattern suggests that whether a child receives services may partly reflect their needs, whereas the intensity of those services does not appear to closely track their early language and developmental profiles. Because intervention exposure was observational and not randomized, these findings cannot speak to whether intervention promotes language growth; rather, they highlight the difficulty of disentangling intervention effects from the developmental characteristics that influence both the need for services and later outcomes.

### Limitations

Several limitations should be considered when interpreting these findings. First, our characterization of language delay and language progress was based solely on expressive language. Expressive language was used to categorize language growth rate given the challenges of reliably assessing receptive language in young autistic populations (Kasari et al., 2013).

Language development is multidimensional, and expressive language may not fully capture changes in nonverbal communication, functional communication, or broader communicative abilities. In addition, verbal DQ and growth rate both draw on expressive language scores at 2 years of age, so some of their association may reflect shared measurement. Future studies should examine multiple domains of language and communication to provide a more comprehensive characterization of developmental trajectories.

Second, harmonization across studies was essential for generating a sufficiently large sample but may have resulted in some loss of specificity. EI could not be compared directly across studies, and intervention hours were unavailable or incomplete for some children. The same intervention label may have represented meaningfully different services across studies; for example, terms such as early intervention or developmental playgroup may encompass different approaches or content.

Third, the relatively small sample size limited statistical power, particularly for analyses examining subgroups and demographic characteristics. Larger samples will be needed to better characterize the contribution of sociodemographic factors to language trajectories. Finally, factors that may shape service receipt, such as access and eligibility, were not measured directly. In addition, information on services received before 2 years of age was not collected, so we cannot determine whether earlier support would have changed children’s language at 2 years of age or their later growth.

### Clinical Relevance

These findings have direct clinical implications, particularly related to how delay and progress are categorized in the assessment of language profiles of young autistic children.

Simply relying on standardized language assessment values would notably underestimate growth in this population’s language development over time. For children with substantial language delays, examining change in age-equivalent scores relative to change in chronological age may provide a more informative measure of developmental progress than standardized scores alone, which may be less sensitive to meaningful changes among children whose abilities fall at the tail end of the distribution.

For providers, these findings also support recommending early intervention, including speech-language therapy, for any toddler with delayed speech or language, rather than waiting to recommend services until an autism evaluation can be completed, which may not occur until after children age out of early intervention eligibility at 3 years of age (Hyman et al., 2020). Because language skills at 2 years of age were the strongest marker of later progress, earlier support may represent a critical opportunity.

Finally, there was substantial variability in the amount and type of intervention services received by autistic toddlers, highlighting considerable heterogeneity in service profiles among children living in the same geographic region. These findings underscore the importance of tailoring intervention to the individual child’s developmental profile and needs, and of continued monitoring and adjustment of intervention plans over time.

## Data Availability

All data produced in the present study are available upon reasonable request to the authors.

## Funding

This secondary analysis was supported by the National Institute on Deafness and Other Communication Disorders (PI: Carol Wilkinson, R21DC022240). The data used in this study are from the Individual Development of Executive Attention (IDEA) Study (PI: Susan Faja), supported by the National Institute of Mental Health (R01MH113928); the Infant Sibling Project (ISP; PIs: Charles Nelson and Helen Tager-Flusberg), supported by the National Institute on Deafness and Other Communication Disorders (R01DC010290); and the Brain Indicators of Developmental Growth (BRIDGE) Study (PI: Carol Wilkinson), supported by the National Institute on Deafness and Other Communication Disorders (K23DC017983). The content is solely the responsibility of the authors and does not necessarily represent the official views of the National Institutes of Health.

## Acknowledgments

We thank the children and families who participated in the IDEA, ISP, and BRIDGE studies, and the research staff who collected and processed the data.

## Notes

### Competing Interest Statement

The authors have declared no competing interest.

### Author Declarations

The Boston Children's Hospital Institutional Review Board approved all procedures, and legal guardians provided written informed consent.

