## Supporting Information for "Heterogeneity of language development and early intervention services in autistic 2-year-olds"

**S1. Intervention Analyses Excluding ISP Participants**

ISP asked about intervention services received since the previous (24-month) visit, whereas IDEA and BRIDGE asked about current services, and ISP had the most missing intervention hours. To examine whether these differences affected the results, all intervention analyses were repeated excluding ISP participants. Methods were identical to those described in the main text: receipt of each type of service was compared between children with and without language delay at 2 years of age with Fisher’s exact tests, weekly hours were compared with Mann–Whitney tests, and linear regressions with heteroskedasticity-robust (HC3) standard errors tested whether total, therapy, and speech therapy hours at 3–4 years of age were associated with verbal developmental quotient (DQ), nonverbal DQ, language delay status, and caregiver education. Occupational therapy, physical therapy, and other developmental/complementary services were not examined separately because, without ISP, only BRIDGE asked about them.

Of the 51 children from IDEA and BRIDGE, 49 had intervention data at 3–4 years of age (32 delayed and 17 not delayed at 2 years of age). Results were consistent with those for the full sample. A similar proportion of delayed and non-delayed children received any intervention (81% vs. 82%), and receipt of each type of service did not differ by delay status (all Fisher’s exact *p*s ≥ .135; Table S1). Total weekly hours did not differ between delayed and non-delayed children (median 8.8 vs. 10.0 hours, Mann–Whitney *p* = .496), nor did therapy hours (median 2.2 vs. 8.0 hours, *p* = .112; Table S2). Total, therapy, and speech therapy hours were not associated with verbal DQ, nonverbal DQ, delay status, or caregiver education, including when analyses were restricted to children with complete hours data (all *p*s ≥ .19; Table S3).

**Table S1**

*Receipt of Intervention Services at 3–4 Years of Age by Language Delay Status at 2 Years of Age, Excluding ISP Participants*

| Service | Delayed | Not delayed | All | *p* |
| --- | --- | --- | --- | --- |
| Any intervention | 26/32 (81) | 14/17 (82) | 40/49 (82) | — |
| Speech therapy | 22/32 (69) [51, 82] | 11/17 (65) [41, 83] | 33/49 (67) [53, 79] | 1.000 |
| ABA | 17/32 (53) [36, 69] | 13/17 (76) [53, 90] | 30/49 (61) [47, 74] | .135 |
| Special education services | 10/32 (31) [18, 49] | 4/17 (24) [10, 47] | 14/49 (29) [18, 42] | .743 |
| Developmental/social groups | 4/32 (13) [5, 28] | 3/17 (18) [6, 41] | 7/49 (14) [7, 27] | .681 |
| EI (type not specified)ᵃ | 3/31 (10) [3, 25] | 0/16 (0) [0, 19] | 3/47 (6) [2, 17] | — |

*Note.* Values are *n* receiving/*N* with data (%) [Wilson 95% CI]. *p* values are from Fisher’s exact tests comparing delayed and not delayed children. ABA = applied behavior analysis; EI = early intervention; ISP = Infant Sibling Project. ᵃIDEA only (current services); not tested because no non-delayed child received EI.

**Table S2**

*Weekly Intervention Hours at 3–4 Years of Age by Language Delay Status at 2 Years of Age, Excluding ISP Participants*

| Measure | Delayed (*n* = 32) | Not delayed (*n* = 17) | Mann–Whitney *p* |
| --- | --- | --- | --- |
| Total hours/week | 8.8 (16.1, 17.9) | 10.0 (16.9, 15.6) | .496 |
| Therapy hours/week | 2.2 (7.3, 10.3) | 8.0 (11.4, 11.2) | .112 |

*Note.* Values are *Mdn* (*M*, *SD*). Total hours/week range = 0–70.0 (delayed) and 0–42.5 (not delayed). Therapy hours include speech therapy, occupational therapy, physical therapy, and applied behavior analysis.

**Table S3**

*Associations of Child and Family Characteristics With Weekly Intervention Hours at 3–4 Years of Age, Excluding ISP Participants*

| Outcome and predictor | *N* | *b* | 95% CI | *p* |
| --- | --- | --- | --- | --- |
| Total hours/week |  |  |  |  |
| Verbal DQ | 49 | −0.05 | [−0.23, 0.13] | .582 |
| Nonverbal DQ | 49 | 0.09 | [−0.26, 0.45] | .600 |
| Language delay at 2 years | 49 | −0.86 | [−10.75, 9.03] | .865 |
| Caregiver education | 48 | −1.26 | [−6.94, 4.42] | .664 |
| Caregiver education, adjusted for verbal DQ | 48 | −0.79 | [−6.71, 5.13] | .793 |
| Therapy hours/week |  |  |  |  |
| Verbal DQ | 49 | 0.00 | [−0.12, 0.12] | .969 |
| Nonverbal DQ | 49 | 0.07 | [−0.09, 0.22] | .422 |
| Language delay at 2 years | 49 | −4.05 | [−10.64, 2.54] | .228 |
| Speech therapy hours/week |  |  |  |  |
| Verbal DQ | 44 | −0.02 | [−0.07, 0.02] | .245 |
| Nonverbal DQ | 44 | −0.04 | [−0.09, 0.02] | .190 |
| Language delay at 2 years | 44 | 1.00 | [−0.52, 2.53] | .197 |
| Total hours/week, complete hours data only |  |  |  |  |
| Verbal DQ | 42 | −0.08 | [−0.28, 0.11] | .396 |
| Nonverbal DQ | 42 | 0.08 | [−0.30, 0.46] | .677 |
| Language delay at 2 years | 42 | 1.24 | [−9.34, 11.82] | .818 |

*Note.* Each row is a separate linear regression with heteroskedasticity-robust (HC3) standard errors, except the adjusted caregiver education model, which also included verbal DQ. *b* = change in hours/week per 1-point DQ, per education level, or for delayed vs. not delayed children. DQ = developmental quotient. Complete hours data excludes children who received a service for which hours were not reported.

**S2. Intervention Exposure and Language Progress**

Among children delayed at 2 years of age, weekly intervention hours at 2 and 3–4 years of age and receipt of services were compared between Progressing and Not Progressing children with Mann–Whitney and Fisher’s exact tests. Logistic regressions examined total hours as a predictor of Progressing status, and linear regressions with HC3 standard errors examined total hours as a predictor of expressive language growth rate, with and without adjustment for verbal DQ at 2 years of age. Because intervention exposure was not randomized, these analyses were considered descriptive.

Weekly intervention hours did not differ between Progressing and Not Progressing children at 2 years of age (total hours: median 1.5 vs. 2.0, Mann–Whitney *p* = .061) or at 3–4 years of age (median 4.0 vs. 16.5, *p* = .726; Table S4), and hours did not predict the odds of Progressing (2 years: odds ratio [OR] = 0.72 per 5 hours/week, 95% CI [0.40, 1.32], *p* = .287; 3–4 years: OR = 0.96, 95% CI [0.78, 1.17], *p* = .660; Table S5). Hours were also not associated with continuous growth rate, either alone or after adjusting for verbal DQ (all *p*s > .40), whereas verbal DQ remained a significant predictor in each model (all *p*s < .001). However, Not Progressing children were more likely than Progressing children to be receiving any intervention at 2 years of age (14 of 14 [100%] vs. 17 of 24 [71%], Fisher’s exact *p* = .033) and to be receiving ABA at 3–4 years of age (10 of 13 [77%] vs. 7 of 19 [37%], *p* = .036). Given the number of comparisons and the small group sizes, these differences should be interpreted cautiously.

**Table S4**

*Intervention Hours and Receipt by Progressing Status Among Children Delayed at 2 Years of Age*

| Measure | Progressing | Not Progressing | *p* |
| --- | --- | --- | --- |
| Weekly hours, *Mdn* [IQR] (*n*) |  |  |  |
| Total hours at 2 years | 1.5 [0.0, 2.8] (23) | 2.0 [2.0, 5.2] (14) | .061 |
| Therapy hours at 2 years | 0.0 [0.0, 1.0] (23) | 0.5 [0.0, 1.9] (14) | .251 |
| Total hours at 3–4 years | 4.0 [0.5, 23.5] (23) | 16.5 [0.0, 32.0] (13) | .726 |
| Therapy hours at 3–4 years | 2.0 [0.0, 4.0] (23) | 4.0 [0.0, 9.0] (13) | .396 |
| Receiving services, *n*/*N* (%) |  |  |  |
| Any intervention at 2 years | 17/24 (71) | 14/14 (100) | .033 |
| Any intervention at 3–4 years | 21/25 (84) | 11/13 (85) | 1.000 |
| Speech therapy at 3–4 years | 15/23 (65) | 9/13 (69) | 1.000 |
| ABA at 3–4 yearsᵃ | 7/19 (37) | 10/13 (77) | .036 |

*Note.* *p* values are from Mann–Whitney tests (hours) and Fisher’s exact tests (receipt). IQR = interquartile range; ABA = applied behavior analysis. ᵃIDEA and BRIDGE only.

**Table S5**

*Intervention Hours as Predictors of Progressing Status and Expressive Language Growth Among Children Delayed at 2 Years of Age*

| Model and predictor | *N* | Estimate | 95% CI | *p* |
| --- | --- | --- | --- | --- |
| Progressing status (OR per 5 hours/week) |  |  |  |  |
| Total hours at 2 years | 37 | 0.72 | [0.40, 1.32] | .287 |
| Total hours at 3–4 years | 36 | 0.96 | [0.78, 1.17] | .660 |
| Growth rate (*b* per hour/week) |  |  |  |  |
| Total hours at 2 years | 37 | −0.015 | [−0.110, 0.080] | .760 |
| Total hours at 2 years, adjusted for verbal DQ | 37 | −0.017 | [−0.122, 0.088] | .751 |
| Verbal DQ | 37 | 0.020 | [0.014, 0.025] | < .001 |
| Total hours at 3–4 years | 36 | −0.004 | [−0.014, 0.006] | .472 |
| Total hours at 3–4 years, adjusted for verbal DQ | 36 | 0.001 | [−0.009, 0.011] | .894 |
| Verbal DQ | 36 | 0.021 | [0.015, 0.027] | < .001 |

*Note.* Progressing status models are separate logistic regressions; growth rate models are linear regressions with heteroskedasticity-robust (HC3) standard errors. OR = odds ratio; DQ = developmental quotient.
